# Perioperative metabolic remodeling in pediatric cardiac surgery: Associations with cardiopulmonary bypass and postoperative outcomes

**DOI:** 10.64898/2026.12.21.26371162

**Authors:** Hanane Bousfoul, Zixiao An, Devon Guerrelli, Anna Chow, Riley Gardiner, Julie A. Reisz, Angelo D’Alessandro, Nikki Gillum Posnack

## Abstract

**Background:** Cardiac surgery with cardiopulmonary bypass (CPB) produces metabolic and physiological stress, however, developmental variations in this response and its relationship to postoperative recovery remain incompletely defined.

**Methods:** Plasma samples were collected from pediatric patients before surgery (PRE), on postoperative day 0 (POD0), and on postoperative day 1 (POD1) from 122 cardiac operations. Operations included no CPB (n=11), crystalloid-primed CPB (n=21), and red blood cell (RBC)-primed CPB (n=90). 129 metabolites were quantified by high-throughput liquid chromatography. Within the RBC-prime group, associations between POD0 metabolites and a composite adverse outcome (including 30-day mortality, extracorporeal membrane oxygenation, or postoperative hospital length of stay) were evaluated using models adjusted for age, weight, and CPB duration.

**Results:** Amino acid depletion was a prominent feature of the early metabolic response to CPB. From baseline to POD0, 50 of 129 metabolites changed significantly after crystalloid-primed CPB and 81 after RBC–primed CPB. Neonates and infants showed similar overall responses but differed in changes in glycolytic intermediates and acylcarnitines. The composite adverse outcome occurred after 28 of 90 RBC-primed operations (31%) and was associated with 16 POD0 metabolites. Higher abundances of pantothenate, leucine, and four short-chain acylcarnitines were associated with higher odds, while metabolites involved in one-carbon, γ-glutamyl, arginine, and energy metabolism were associated with lower odds of adverse outcomes.

**Conclusions:** Pediatric CPB produces extensive metabolic remodeling that remains evident on POD1. Early postoperative signatures involving mitochondrial substrate utilization, redox regulation, and arginine metabolism were associated with adverse recovery and warrant validation as potential markers of postoperative risk.

**What New Question Does This Study Raise?:**

- Can early postoperative metabolic profiles identify patients at risk for adverse recovery beyond age, body size, and CPB duration?

**What Question Should Be Addressed Next?:**

- Multicenter studies should determine whether these POD0 associations are reproducible, remain associated with individual outcomes, and improve risk stratification beyond established clinical measures.
- Longitudinal quantitative studies integrating transfusion, organ function, and pathway-specific functional measurements are needed to determine whether these profiles represent transient exposure markers or potentially modifiable mechanisms of postoperative recovery.

## INTRODUCTION

Congenital heart disease (CHD) affects approximately 8 per 1,000 live births and remains a leading indication for major surgery during infancy ^1,2^. Many corrective and palliative procedures require cardiopulmonary bypass (CPB), which exposes patients to unique physiologic stressors including blood contact with non-endothelial surfaces, ischemia-reperfusion injury, hemodilution, transfusion of blood products, and systemic inflammation ^3^. These stressors can disrupt endothelial function, redox homeostasis, vascular regulation, and cellular energetics during the perioperative period ^4^. Although advances in surgical and perioperative management have substantially improved patient survival, recovery trajectories remain highly variable, particularly among neonates and young infants with underdeveloped metabolic systems ^2,5^.

Metabolomic profiling provides a systems-level approach to characterize dynamic changes to small molecules, which reflect real-time changes in cellular physiology and, in the clinics, surgical patient endotype trajectories ^6^. Prior studies have reported perturbations in circulating levels of amino acids, energy, redox, and lipid metabolites after cardiac surgery ^7^ or transfusion ^8–10^. Further, in pediatric cardiac surgery patients, specific perioperative metabolic signatures have been associated with mortality, morbidity, and other complications ^11–14^. As such, metabolomics approaches can pinpoint dysregulated biological pathways, support diagnostic biomarker discovery, and inform postoperative risk stratification to improve patient monitoring ^15^. However, the respective influences of CPB exposure and developmental age on perioperative metabolic response remain incompletely understood.

Among the pathways affected by cardiac surgery, the arginine-nitric oxide (NO)-polyamine pathway has emerged as a pathway of interest due to its role in vascular tone, tissue perfusion, bioenergetics, and redox regulation ^16^. Briefly, arginine is converted to citrulline and NO by nitric oxide synthase (NOS), or to ornithine by arginase. Ornithine-dependent pathways generate proline, glutamate, and polyamines, whereas creatine synthesis proceeds through guanidinoacetate ^17^. Disturbances in arginine bioavailability or arginase activity have been reported after congenital heart surgery and have been associated with impaired NO signaling and cardiovascular instability ^16^. Downstream polyamines, including spermidine and spermine, have also been implicated in ischemia-reperfusion injury and oxidative stress ^18^, are important regulators of cellular growth, stress response, and redox homeostasis ^19^, and are known to be developmentally regulated ^20,21^, while also being impacted by demographics such as age and sex ^22,23^. Nevertheless, perioperative changes in circulating arginine-NO-polyamine metabolites remain poorly characterized in neonates and infants.

In this single-center observational study, we quantified longitudinal changes in 129 plasma metabolites before surgery (PRE), on postoperative day 0 (POD0), and on postoperative day 1 (POD1) across pediatric cardiac operations performed without CPB or with crystalloid- or RBC-primed circuits. We then tested whether developmental age modified the perioperative response and examined arginine–nitric oxide–polyamine metabolism because of its relevance to vascular regulation, cellular energetics, and oxidative stress. Finally, within the RBC-prime group, we evaluated whether POD0 metabolite abundance was associated with a composite adverse outcome, including death within 30 days of surgery, extracorporeal membrane oxygenation (ECMO) support, or a prolonged hospital stay. These analyses were designed to define shared and developmentally patterned perioperative responses and identify early metabolic features associated with a higher-risk postoperative recovery.

## METHODS

### Study design and population

This observational study analyzed the perioperative plasma metabolome of pediatric patients undergoing cardiac surgery at Children’s National Hospital. The study was approved by the Children’s National Hospital Institutional Review Board (#9620). The cohort and sample collection were described previously ^24^. Plasma samples were collected from 122 cardiac operations performed on 111 unique patients ranging from 1 day to 17 years of age. Eleven patients contributed samples from a second operation, with a mean interval of 32.9 days between operations. Operations were categorized according to CPB exposure and circuit prime composition: no CPB (n=11), including thoracotomy procedures without CPB; CPB with crystalloid-based prime (n=21); and CPB with RBC-based prime (n=90). Institutional practice favors the use of RBC units stored for 10 days or less for pediatric CPB, although storage duration was not recorded for individual units in this study. RBCs were irradiated at the time of use. In general, patients weighing less than 5 kg received RBCs washed using a cell-saver device; those weighing 5-15 kg received unwashed RBCs, and those weighing more than 15 kg received a crystalloid-based prime without RBCs.

### Blood sample collection and processing

Plasma samples were obtained from routine clinical laboratory testing, primarily in heparin-containing tubes. PRE samples were predominately collected the day before or on the morning of surgery. Postoperative samples were collected upon arrival to the cardiac intensive care unit on POD0 and the morning of POD1. Plasma was aliquoted, stored at –80 °C, and shipped on dry ice to the University of Colorado Anschutz. Sample preparation and mass spectrometry were performed using previously described methods ^25^. Briefly, 10 μL of plasma was diluted 1 to 25 in cold methanol-acetonitrile-water (5:3:2 v/v/v) prior to vortexing and centrifugation as described. Supernatants were analyzed using a Vanquish UHPLC coupled to an Orbitrap Exploris 120 mass spectrometer (Thermo Fisher Scientific) following previously published methods ^26^, with chromatographic gradient conditions as described by Ionescu et al. (2026). Annotation (**Supplemental Table 1**) and peak integration for compounds in central energy and redox metabolism were performed using El-Maven (Elucidata) against an in-house library of standards.

### Metabolomics data processing and statistical analysis

Metabolomics data were processed in Python using a reproducible notebook in Microsoft Azure Databricks. The dataset included 129 named metabolites measured at PRE, POD0, and POD1. Within the RBC-prime cohort, patients were stratified as neonates (30 days or younger) or infants (31–365 days); patients older than 365 days were excluded from categorical age comparisons. Metabolite values were normalized by probabilistic quotient normalization (PQN) ^28^, using the median measured-metabolite abundance across samples as the reference profile, and were then log₂-transformed as log₂ (x + 1) to reduce skewness. PQN and log₂-normalized metabolite values per surgery are provided in **Supplemental Table 2**. Metabolite values of zero were treated as below the limit of detection. For multivariate visualization, PQN-normalized and log₂-transformed values were additionally Pareto-scaled by mean-centering and dividing by the square root of the standard deviation (Van Den Berg et al., 2006). Pareto-scaled data were used only for partial least squares discriminant analysis (PLS-DA); all other analyses used PQN-normalized, log₂-transformed values without Pareto scaling.

Repeated measurements across timepoints were assessed using paired Wilcoxon signed-rank tests. Fold-change was calculated as the mean within-operation difference (POD1-PRE, POD0-PRE) on the log₂ scale. P-values were adjusted using the Benjamini–Hochberg false discovery rate (FDR) (Benjamini & Hochberg, 1995) and metabolic features were considered significantly altered at FDR <0.05 and an absolute mean log₂ fold-change threshold of 0.3.

Overlap in metabolites showing significant within-group changes relative to PRE between neonates and infants was summarized using Venn diagrams. Between-group comparisons used the Mann–Whitney U or Kruskal–Wallis test, as appropriate. Age-group differences in within-operation changes were assessed using Mann–Whitney U tests with FDR correction. Fold-change concordance scatterplots compared mean within-operation changes between neonates and infants at POD0 and POD1 relative to PRE, with Spearman rank correlations used to assess overall concordance across metabolites. Associations between metabolite abundance and age were assessed using Spearman rank correlation. For citrulline, between-group differences at POD0 were assessed using ANCOVA with preoperative citrulline as covariate. Because spermine was below the limit of detection in many POD0 samples, multivariable logistic regression was used to assess associations of below-detection status with CPB duration, age, and preoperative spermine. Cross clamp time was also examined in separate and combined models. PLS-DA models were evaluated by R²Y, cross-validated Q² (7-fold), and permutation testing (n = 999) ^31^. Analyses used pandas and NumPy for data handling, scikit-learn for PLS-DA, and SciPy and statsmodels for statistical testing. Figures were generated with Matplotlib and seaborn.

### Associations with postoperative outcomes

Associations between POD0 metabolite abundance and postoperative outcomes were evaluated within the RBC-prime group (n = 90). The primary outcome was a composite adverse outcome, including: death within 30 days of surgery, requirement for ECMO, or postoperative hospital length of stay above the 75th percentile of the RBC-prime group (>26 days). Unadjusted logistic regression was performed first, followed by a multivariable model adjusted for age, weight, and CPB duration, with odds ratios expressed per standard deviation of log₂-transformed, PQN-normalized abundance. Within each model, p-values were corrected across the 129 metabolites using the Benjamini–Hochberg false discovery rate (FDR), with FDR <0.10 considered significant.

## RESULTS

### Cohort characteristics and perioperative metabolomic trajectories

The study included 111 patients undergoing 122 operations grouped by cardiopulmonary bypass (CPB) exposure and circuit prime (**Table 1**). Plasma sampling times were comparable across groups. As previously described ^24^, samples were collected preoperatively (PRE), approximately 1 hour after surgery or 3 hours after CPB weaning (POD0), and 13–15 hours after surgery (POD1). Age and weight differed across groups (Kruskal–Wallis, p=9 × 10⁻¹² and p=2.5 × 10⁻¹², respectively; **Figure 1A, B**). Patients receiving RBC-primed circuits were younger and weighed less than those receiving crystalloid-primed circuits (median age, 0.3 versus 5.4 years), consistent with the preferential use of RBC prime in younger patients. Neonates and infants made up a larger proportion of the no-CPB and RBC-prime groups, whereas the crystalloid-prime group predominately included older infants and children.

**Table 1.**
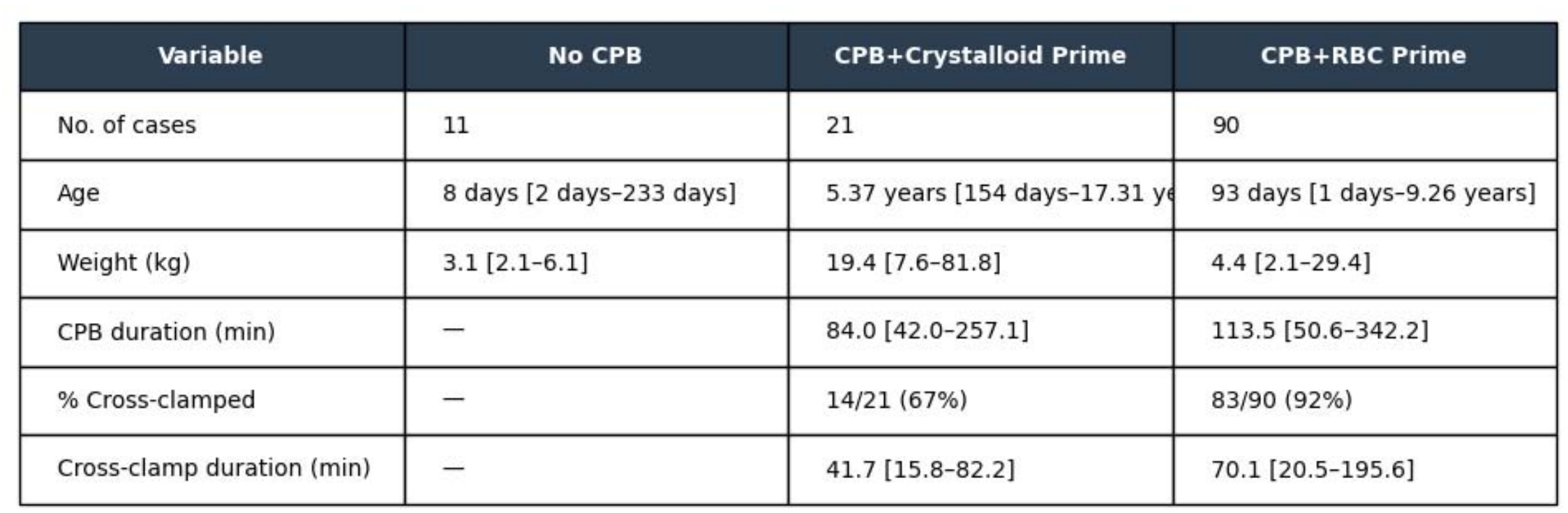
Cohort characteristics and sample collection timing by group. Values are reported as median [range].

| **Variable** | **No CPB** | **CPB+Crystalloid Prime** | **CPB+RBC Prime** |
|---|---|---|---|
| No. of cases | 11 | 21 | 90 |
| Age | 8 days [2 days–233 days] | 5.37 years [154 days–17.31 ye[illegible] | 93 days [1 days–9.26 years] |
| Weight (kg) | 3.1 [2.1–6.1] | 19.4 [7.6–81.8] | 4.4 [2.1–29.4] |
| CPB duration (min) | — | 84.0 [42.0–257.1] | 113.5 [50.6–342.2] |
| % Cross-clamped | — | 14/21 (67%) | 83/90 (92%) |
| Cross-clamp duration (min) | — | 41.7 [15.8–82.2] | 70.1 [20.5–195.6] |

**Figure 1.**
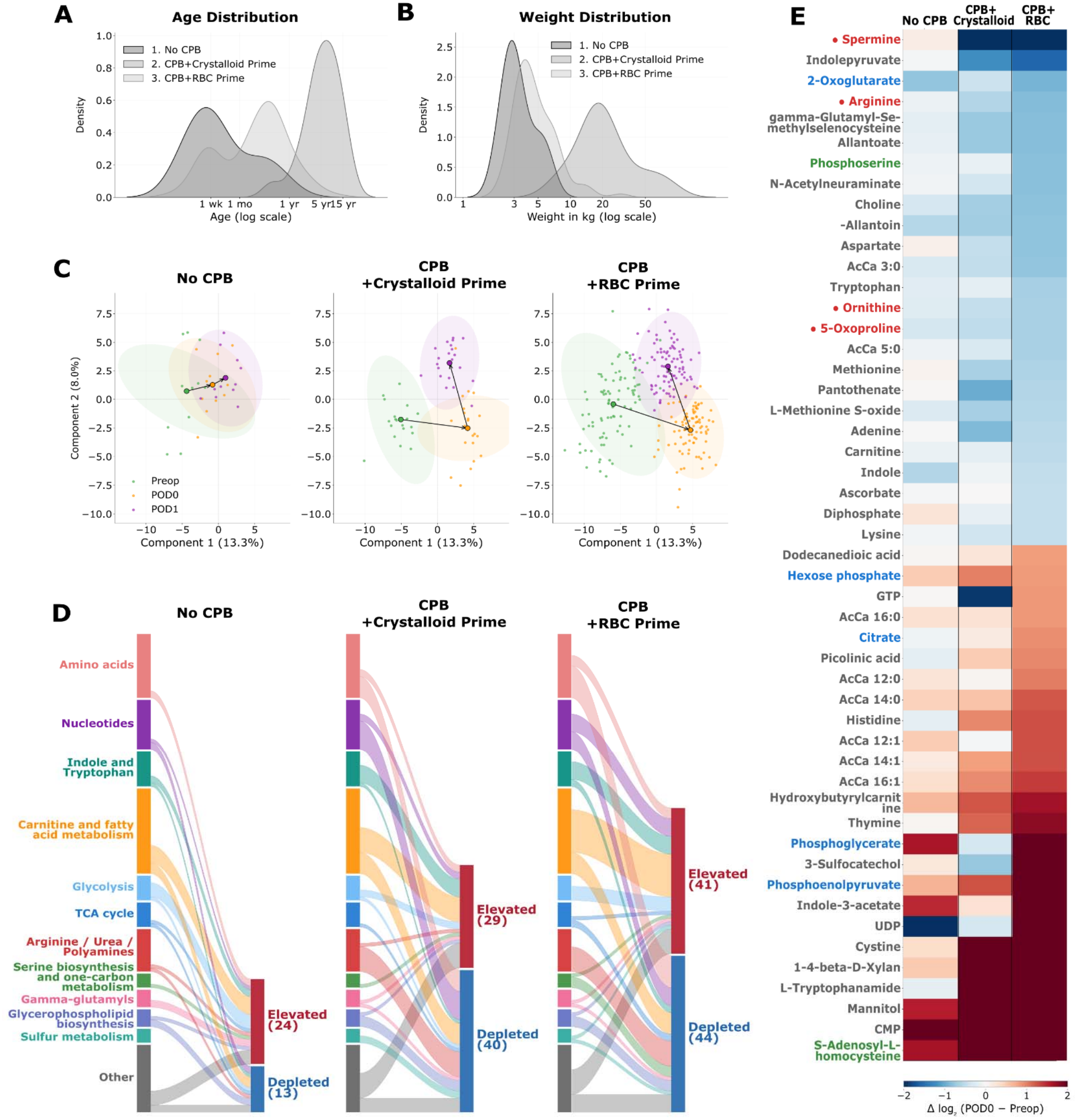
Perioperative metabolomic profiles across surgical groups. **(A)** Age distribution of patients in the No CPB (*n* = 11), CPB + crystalloid prime (*n* = 21), and CPB + RBC prime (*n* = 90) groups. **(B)** Weight distribution across surgical groups. **(C)** Partial least squares discriminant analysis (PLS-DA) of all 129 measured metabolites. (Pareto-scaled) with timepoint as the class variable, plotted separately by group. Points represent individual samples at PRE, POD0, and POD1; large markers denote group centroids, and shaded ellipses denote 95% confidence regions. Component 1 and Component 2 explained 13.3% and 8.0% of the variance, respectively (R²Y = 0.610, Q² = 0.575; 7-fold cross-validation; permutation *p* < 0.001). **(D)** Sankey diagram showing pathway-by-direction changes by group. Perturbed metabolites totaled 37 of 129 (29%) in the No CPB group, 69 (53%) in the CPB + crystalloid prime group, and 85 (66%) in the CPB + RBC prime group. **(E)** Heatmap of mean within-operation change from PRE to POD0 (Δlog₂) for the 25 metabolites with the largest decreases and the 25 with the largest increases in the CPB + RBC prime group, ordered by Δlog₂ in that group. Red indicates elevation and blue depletion at POD0. Values beyond the color scale (±2) are reported in **Supplemental Table 3**. Metabolite names are colored by pathway class: arginine–nitric oxide-related (red), energy metabolism (blue), methylation (green), and other (gray). Arginine–nitric oxide-related pathway metabolites are also marked with a red dot.

To examine perioperative metabolomic trajectories, we used PLS-DA with all 129 metabolic features and sample timepoint as the class variable, then plotted results by surgical group (**Figure 1C**). The model separated the PRE, POD0, and POD1 profiles (R²Y=0.610, Q²=0.575; permutation p<0.001), with Components 1 and 2 explaining 13.3% and 8.0% of the total variance, respectively. From PRE to POD0, both CPB groups showed marked shifts in the same direction, consistent with a coordinated metabolic response. This shift was greatest in the RBC-prime group, although age, weight, and the duration of CPB and cross-clamping also differed between the two CPB groups (**Table 1**). By POD1, both CPB groups had moved partially toward their PRE profiles along Component 1 but further from the PRE baseline along Component 2, indicating continued postoperative change. The no-CPB group remained relatively stable across all three timepoints.

### Pathway distribution of perioperative metabolomic remodeling

Consistent with the PLS-DA profiles, individual-feature analysis shows that more metabolites change from PRE to POD0 in both CPB groups, compared to the no-CPB group (**Figure 1D, E; Supplemental Table 3**). Using a descriptive effect-size threshold of |mean Δlog₂|>0.3, the number of perturbed features increased from 37 of 129 (29%) without CPB, to 69 (53%) with crystalloid prime, and 85 (66%) with RBC prime (**Figure 1D**). Amino acid perturbations increased from 2 of 19 metabolites without CPB, to 9 with crystalloid prime, and 13 with RBC prime. In the RBC-prime group, changes were also prominent in serine and one-carbon metabolism (4 of 4), carnitine and fatty acid metabolism (18 of 24), nucleotides (10 of 14), and indole/tryptophan metabolism (7 of 10). Within the arginine/urea/polyamine pathway, 6 of 10 metabolites met the threshold with crystalloid prime and 5 of 10 with RBC prime, compared with 1 of 10 without CPB.

When both |mean Δlog₂|>0.3 and FDR<0.05 were required (paired Wilcoxon signed-rank tests), no features changed significantly without CPB, compared with 50 with crystalloid prime (30 decreased and 20 increased) and 81 with RBC prime (43 decreased and 38 increased). **Figure 1E** shows the 25 largest decreases and 25 largest increases in the RBC-prime group, ranked by mean within-operation change, regardless of significance. The direction of change was broadly similar across both CPB groups. The largest decreases with RBC prime were in spermine (Δlog₂ = −2.78), indolepyruvate (−1.58), 2-oxoglutarate (i.e alpha-ketoglutarate, −0.93), arginine (−0.86), and γ-glutamyl-Se-methylselenocysteine (−0.85). The mean decline in spermine reflected undetectable POD0 levels in 20 of 78 RBC-primed operations (26%) among patients aged ≤365 days. *S*-Adenosyl-L-homocysteine (SAH) and cytidine monophosphate (CMP) showed large increases after CPB, although undetectable PRE levels in some patients limited fold-change estimates. CMP also tended to increase without CPB (q = 0.094), suggesting that its increase may not be specific to CPB. L-Tryptophanamide and cystine (i.e. cysteine disulfide) increased appreciably (Δlog₂ = +5.55 and +3.22, respectively). Both SAH and cystine increased in the two CPB groups, consistent with perioperative changes in methionine-cycle and redox metabolism.

Several postoperative increases were consistent with external perioperative exposures. Mannitol increased markedly (Δlog₂ = +6.29), consistent with its inclusion in the CPB prime, and citrate increased particularly with RBC prime (+0.94), consistent with exposure to citrate-containing blood products. Adenine and (*S*)(+)-allantoin are present in stored blood products, so their postoperative levels may reflect both transfusion exposure and patient metabolism (Yoshida et al., 2019). A signal provisionally annotated as 1-4-beta-D-xylan increased only in the CPB groups (+4.56 with crystalloid, +4.62 with RBC prime); similar signals were previously reported in stored platelets and after transfusion, suggesting an exogenous source ^33^

### Developmental variation in metabolic responses to CPB with RBC prime

To examine developmental variation in the response to CPB, we focused on the RBC-prime group, the largest cohort, which allowed us to compare neonates (≤30 days, n=26) and infants (31–365 days, n=52) within a single category. PRE profiles differed between age groups, potentially reflecting differences in maturation or disease phenotype, but their perioperative trajectories were broadly similar (**Figure 2A**). PLS-DA separated the PRE, POD0, and POD1 profiles in both groups, with Components 1 and 2 explaining 15.4% and 7.2% of total variance, respectively. Both groups showed the greatest shift from PRE to POD0; by POD1, their profiles had moved away from POD0 but had yet to return to baseline.

**Figure 2.**
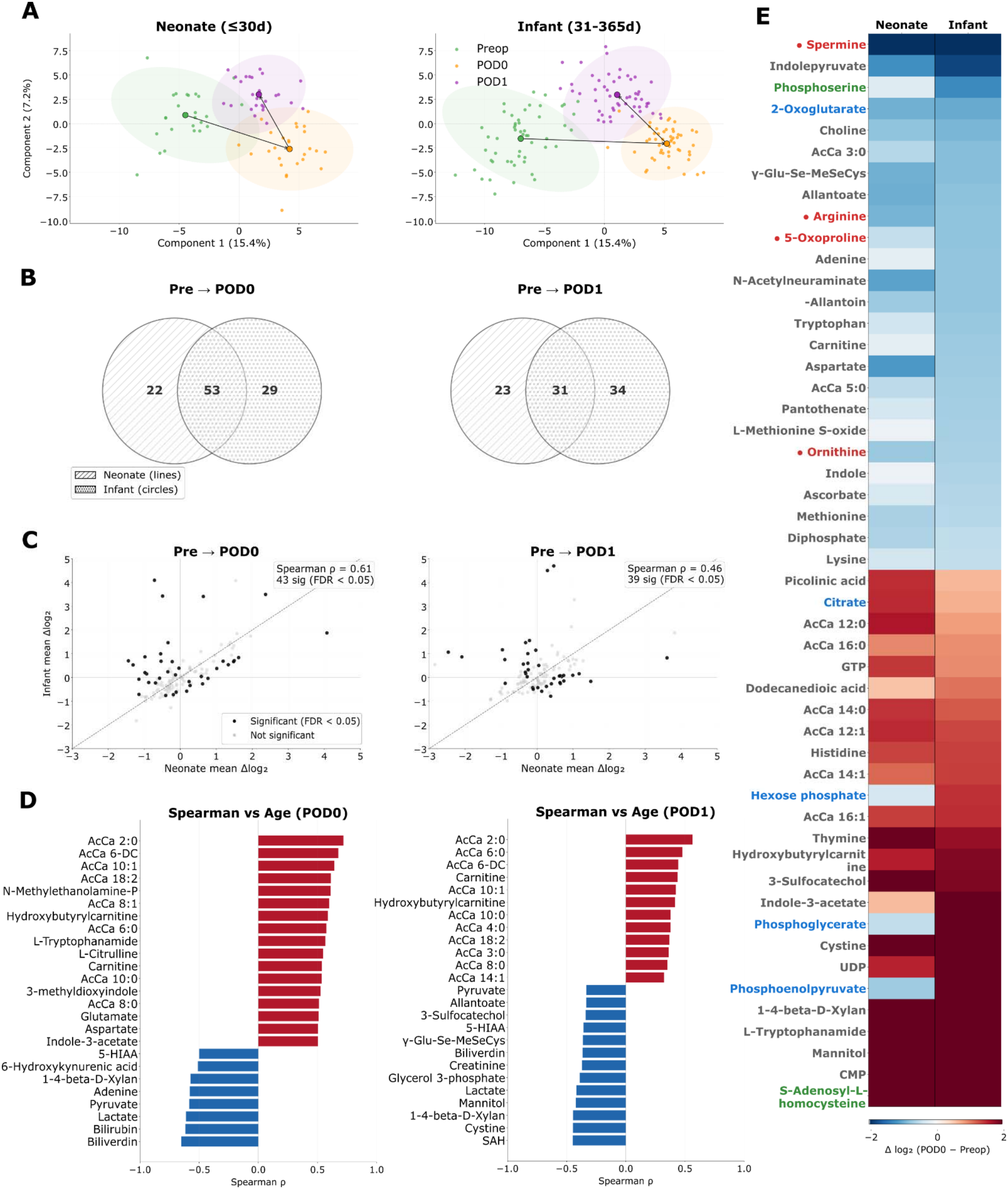
Age-dependent perioperative metabolic responses within the CPB + RBC prime group. Analyses included patients aged ≤365 days with paired samples (neonates ≤30 days, *n* = 26; infants 31–365 days, *n* = 52); patients >365 days were excluded. **(A)** PLS-DA of all 129 measured metabolites (Pareto-scaled) with timepoint as the class variable, plotted separately for neonates and infants. Component 1 and Component 2 explained 15.4% and 7.2% of the variance, respectively; markers and ellipses are as in Figure 1C. **(B)** Venn diagrams showing shared and age-group-specific metabolites significantly altered from PRE to POD0 and PRE to POD1 (paired Wilcoxon, FDR < 0.05 and |mean Δlog₂| > 0.3). Significant metabolites numbered 75 in neonates and 82 in infants at POD0, with 53 shared, and 54 and 65 at POD1, with 31 shared. **(C)** Fold-change concordance scatterplots comparing mean within-operation changes (Δlog₂) between neonates and infants from PRE to POD0 and PRE to POD1. The dashed diagonal indicates equal changes; black points indicate significant between-age differences (Mann–Whitney U, FDR < 0.05). In total, 43 of 129 metabolites differed significantly at POD0 and 39 at POD1, with Spearman correlations of ρ = 0.61 and 0.46, respectively. CMP and SAH fall outside the displayed ranges. **(D)** The 25 strongest Spearman rank correlations between metabolite level and age in days at POD0 and POD1. Red bars indicate positive, and blue bars indicate negative correlations with age. **(E)** Heatmap of mean within-operation change from PRE to POD0 (Δlog₂) by age group for the same 50 metabolites shown in Figure 1E, ordered by Δlog₂ in infants. Metabolite label colors and the arginine–nitric oxide-related pathway marker are as in Figure 1E. SAH, *S*-adenosyl-L-homocysteine; 5-HIAA, 5-hydroxyindoleacetate; *N*-Methylethanolamine-P, *N*-methylethanolamine phosphate; γ-Glu-Se-MeSeCys, γ-glutamyl-Se-methylselenocysteine.

From PRE to POD0, 75 metabolites changed significantly in neonates (32 increased, 43 decreased) and 82 in infants (40 increased, 42 decreased) by paired Wilcoxon testing (FDR < 0.05 and |mean Δlog₂| > 0.3; **Figure 2B; Supplemental Table 4**). By POD1, fewer metabolites differed from PRE in either group, with 54 in neonates (28 increased, 26 decreased) and 65 in infants (37 increased, 28 decreased), including 31 shared between groups. Decreases predominated within the arginine/urea/polyamine pathway at both postoperative timepoints. At POD0, arginine, ornithine, *trans*-4-hydroxy-L-proline, and spermine were decreased in both groups, while decreases in *N*-acetylornithine and spermidine reached significance only in infants. Several large increases were influenced by PRE detectability or may reflect perioperative exposures. For example, CMP and SAH were undetectable preoperatively in many patients, including 28 of 52 infants for SAH. Mannitol and 1,4-beta-D-xylan increased in both age groups, consistent with the findings in the full RBC-prime cohort.

Across metabolites, mean changes from PRE were positively correlated between neonates and infants at POD0 (Spearman ρ = 0.61) and POD1 (ρ = 0.46). Nevertheless, a direct comparison of these changes identified age-group differences for 43 of 129 metabolites (33%) at POD0 and 39 (30%) at POD1 (Mann–Whitney U, FDR < 0.05; **Figure 2C, E; Supplemental Table 4**). Several acylcarnitines increased more in neonates, whereas the glycolytic intermediates hexose phosphate, phosphoglycerate, and phosphoenolpyruvate increased only in infants. Glucose increased in both groups (Δlog₂ = +0.74 in neonates and +0.32 in infants). Pyruvate and lactate decreased in infants (−0.58 and −0.34, respectively), with neither changing significantly in neonates. Phosphoserine also decreased more in infants (−1.27) than in neonates (−0.26). When age was analyzed continuously, older age was associated with higher POD0 levels of several acylcarnitines and younger age with higher lactate and pyruvate levels (**Supplemental Figure 1**). Age associations were generally weaker by POD1 (**Figure 2D**).

### Perioperative changes in arginine and polyamine metabolism

Given prior reports of arginine depletion after pediatric CPB ^16^, we examined arginine-related metabolites and selected ratios in neonates and infants receiving RBC-primed CPB (**Figure 3**). Both age groups showed similar trajectories. Arginine decreased from PRE to POD0 and remained below baseline at POD1, with ornithine following a similar course. Citrulline increased transiently at POD0 before returning toward baseline at POD1. After adjustment for preoperative citrulline, POD0 levels did not differ significantly between the RBC-prime and no-CPB groups (ANCOVA, p=0.67). The ornithine:arginine ratio increased slightly at POD0, while the citrulline:arginine ratio increased more markedly (median log₂ ratio, −3.05 to −1.73 in neonates and −2.07 to −0.99 in infants). Both ratios moved toward baseline by POD1. Creatine, creatinine, spermidine, and guanidinoacetate showed smaller changes with similar trajectories across age groups. Of interest, spermine was nondetectable at POD0 in 20 of 78 RBC-primed operations (26%) in neonates and infants, and was detectable again by POD1 in most affected cases. Each additional 30 minutes of CPB was associated with 42% higher odds of undetectable spermine at POD0 (OR=1.42, p=0.008). Cross-clamp and CPB durations were strongly correlated (Spearman ρ=0.88), limiting the interpretation of the independent association between cross-clamp duration and undetectable POD0 spermine (OR=0.67, p=0.39).

**Figure 3.**
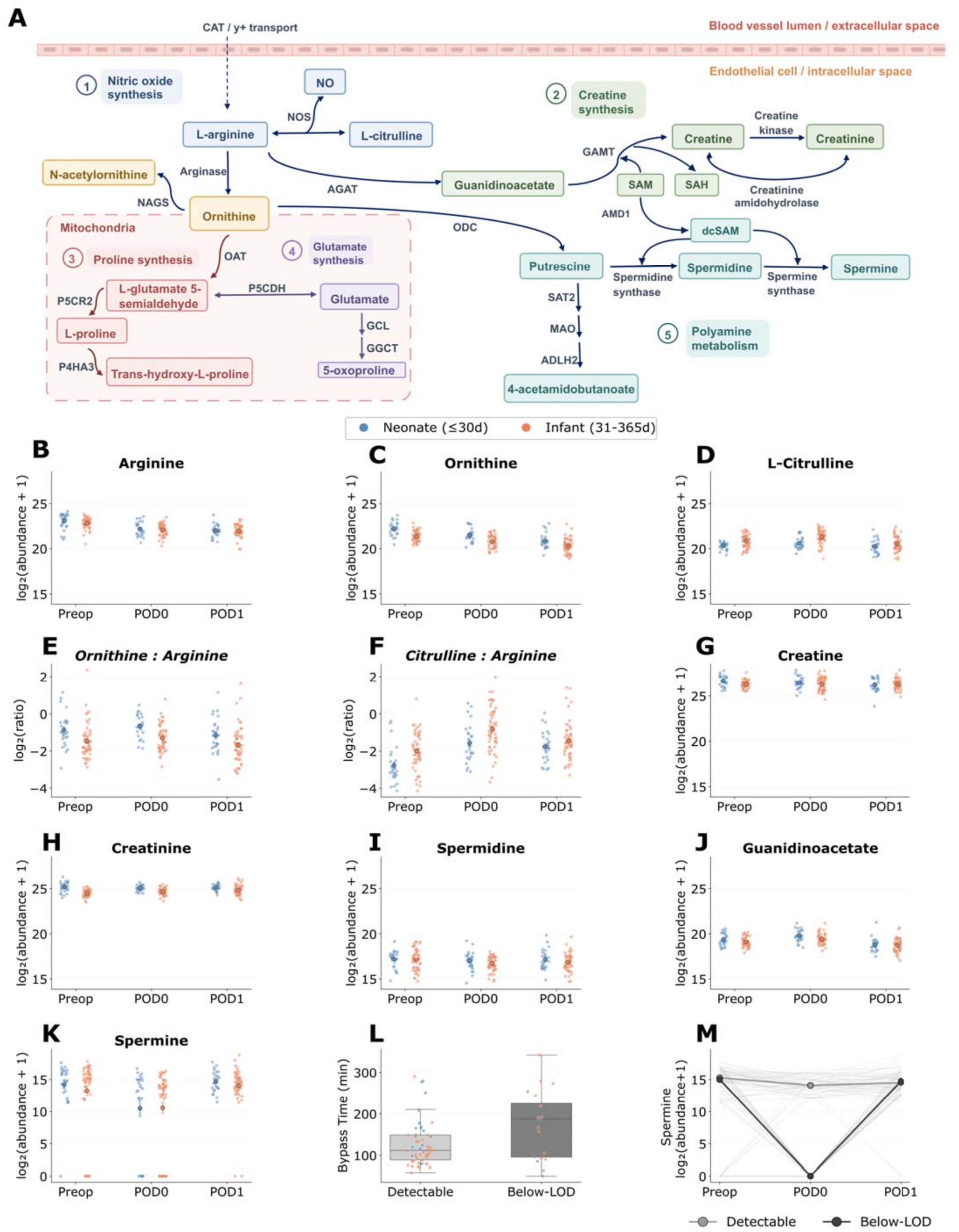
The arginine–nitric oxide-related pathway and metabolite shifts following CPB with RBC prime. **(A)** Schematic of the arginine–nitric oxide metabolic pathway. Arginine serves as the central substrate for nitric oxide synthesis via nitric oxide synthase and is metabolized through arginine and ornithine-dependent branches including nitric oxide synthesis, creatine synthesis, proline synthesis, glutamate synthesis, and polyamine metabolism. Metabolite localization is shown relative to the vascular lumen/extracellular space, the endothelial intracellular compartment, and mitochondria. Arrows indicate enzymatic conversion steps; enzyme abbreviations are defined below. Diagrams adapted from the KEGG Pathway Database (hsa00220, hsa00330, hsa00480) (Kanehisa & Goto, 2000; Kanehisa et al., 2025) and (Chen et al., 2021). **(B–D, G–J)** Individual metabolite abundances at PRE, POD0, and POD1, stratified by age group (blue = neonates ≤30 days; orange = infants 31–365 days). Large markers with error bars represent mean ± SEM; small dots represent individual patients. **(E–F)** Substrate ratios for Ornithine:Arginine and Citrulline:Arginine, plotted identically. **(K)** Spermine abundance across timepoints, showing a subset of patients, whose spermine values were below the limit of detection (LOD) at POD0; below-LOD values were represented as log₂(abundance + 1) = 0. **(L)** CPB duration (minutes) in patients with detectable versus below-LOD spermine at POD0. Individual points colored by age group. **(M)** Individual spermine recovery trajectories from PRE through POD1, stratified by POD0 detectability status. Bold lines with large markers represent group medians; faint lines represent individual patients. Gray = detectable at POD0; black = below-LOD at POD0. *CAT/y+ denotes the cationic amino acid transporter (y+ system). Enzymes shown in panel A include nitric oxide synthase (NOS), glutamate N-acetyltransferase (NAGS), glycine amidinotransferase (AGAT), guanidinoacetate N-methyltransferase (GAMT), ornithine aminotransferase (OAT), pyrroline-5-carboxylate reductase 2 (P5CR2), prolyl 4-hydroxylase subunit alpha 3 (P4HA3), 1-pyrroline-5-carboxylate dehydrogenase (P5CDH), glutamate-cysteine ligase (GCL),* γ*-glutamylcyclotransferase (GGCT), ornithine decarboxylase (ODC), diamine N-acetyltransferase 2 (SAT2), monoamine oxidase (MAO), aldehyde dehydrogenase (ALDH), and S-adenosylmethionine decarboxylase 1 (AMD1)*.

### Postoperative metabolites associated with composite adverse outcome

We next examined whether metabolite levels on the day of surgery (POD0) were associated with a composite adverse outcome among patients undergoing RBC-primed CPB. The composite adverse outcome occurred after 28 of 90 operations (31%) and included death within 30 days, need for ECMO, or postoperative hospitalization exceeding the group’s 75th percentile (>26 days). After adjustment for age, weight, and CPB duration, 16 POD0 metabolites met the false discovery rate threshold (FDR <0.10; **Figure 4A; Supplemental Table 5**). Pantothenate showed the strongest association with higher odds of the outcome (OR=4.67 per 1-SD increase in abundance, p=0.0009). Higher levels of leucine (OR=2.37, p=0.009) and four short-chain acylcarnitines (AcCa 5:0, 4-DC, 3:0, and 5:1) were also associated with higher odds of the composite adverse outcome (acylcarnitine ORs, 2.36–2.59).

**Figure 4.**
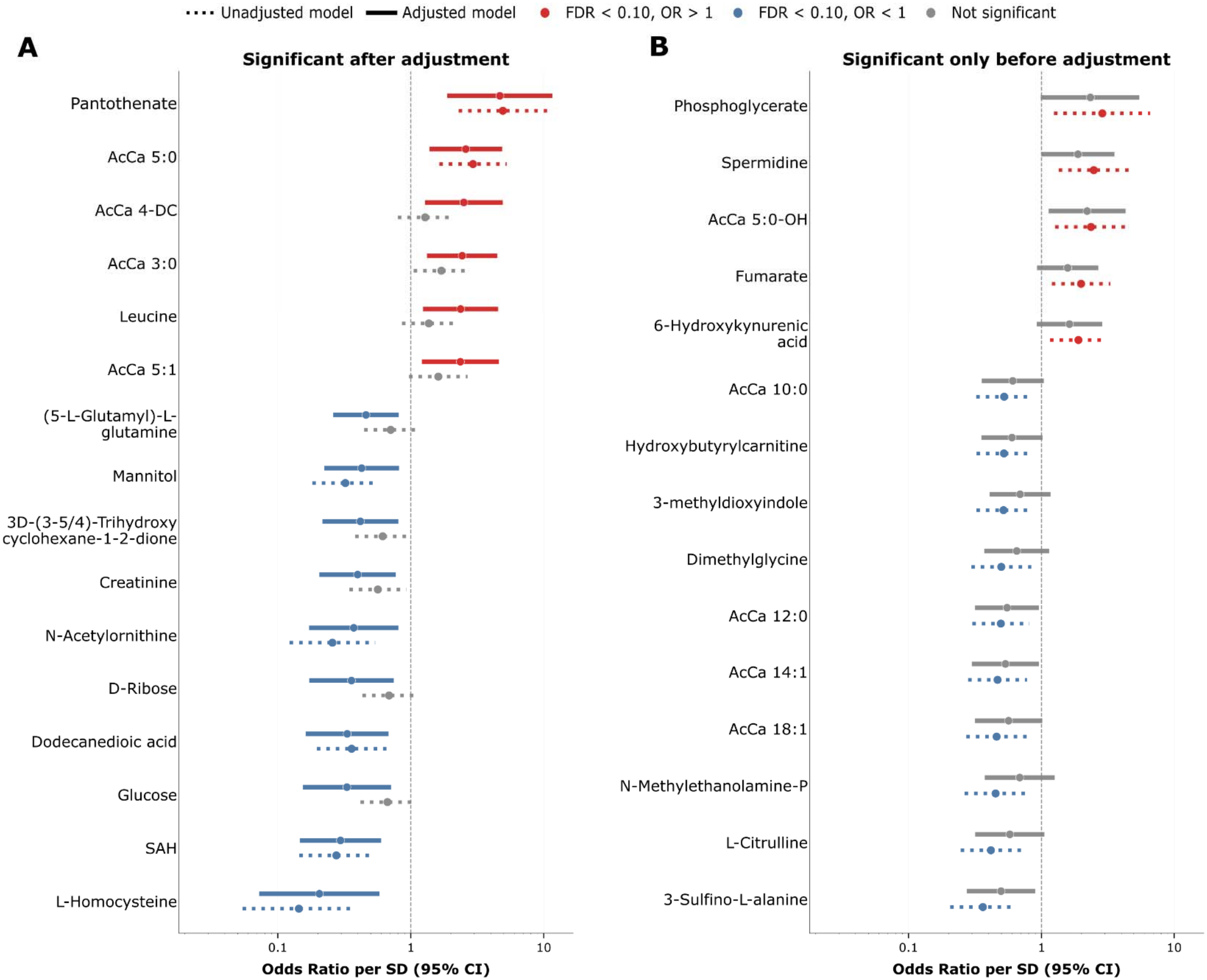
Postoperative metabolites associated with a composite adverse outcome in the CPB + RBC prime group. The composite outcome was death within 30 days, ECMO requirement, or postoperative hospital length of stay above the 75th percentile of the RBC-prime group (>26 days). Among 90 surgeries, 28 met the composite outcome. Of 129 measured metabolites screened at POD0, 31 met the Benjamini–Hochberg FDR threshold (q < 0.10) in at least one model and are shown. **(A)** Sixteen metabolites were significant after adjustment for age, CPB time, and weight, ordered by adjusted odds ratio. **(B)** Fifteen were significant only in the unadjusted model, ordered by unadjusted odds ratio. Points show odds ratios per 1-SD increase in log2-transformed metabolite abundance on a logarithmic axis; horizontal lines show 95% confidence intervals. Dotted lines represent unadjusted models and solid lines adjusted models. Red and blue indicate significant associations with higher and lower odds, respectively; gray indicates non-significance in that model. The vertical dashed line marks OR = 1. SAH, *S*-adenosyl-L-homocysteine; *N*-Methylethanolamine-P, *N*-methylethanolamine phosphate.

Higher levels of several metabolites involved in one-carbon and γ-glutamyl metabolism were associated with lower odds of the same outcome, including homocysteine (OR=0.21), SAH (OR=0.30), and γ-glutamylglutamine (OR=0.46). Similar associations were observed for the arginine-related metabolites N-acetylornithine (OR=0.37) and creatinine (OR=0.40), as well as glucose (OR=0.33), D-ribose (OR=0.36), dodecanedioic acid (OR=0.33), and mannitol (OR=0.43). POD0 glucose and mannitol levels may partly reflect exposure to the circuit priming solution. In unadjusted analyses, higher citrulline was associated with lower odds (OR=0.42, p=0.001) and higher spermidine with higher odds (OR=2.47, p=0.004). Neither met the false discovery threshold after adjustment (**Figure 4B; Supplemental Table 5**). These exploratory associations identify metabolic pathways for external validation as potential markers of postoperative recovery.

## DISCUSSION

In this cohort of 122 pediatric cardiac operations, the largest shifts in plasma metabolite profiles occurred between PRE and POD0 in both CPB groups, with comparatively little change after surgery without CPB. By POD1, the profiles of both CPB groups had shifted away from their immediate postoperative state but had yet to return to baseline. Neonates and infants shared the overall direction of this response, although the magnitude of change differed for several glycolytic intermediates and acylcarnitines. Arginine and ornithine declined in both age groups, with arginine remaining below baseline at POD1. Within the RBC-prime group, higher POD0 levels of leucine and four short-chain acylcarnitines were associated with higher odds of the composite adverse outcome, while higher levels of several metabolites involved in one-carbon and γ-glutamyl metabolism were associated with lower odds.

### Perioperative changes in circulating amino acids

From PRE to POD0, 9 of 19 circulating amino acids changed in abundance after crystalloid-primed and 13 of 19 after RBC-primed CPB. The declines observed in our cohort are consistent with those reported by Olsen et al., who found that 16 of 19 circulating amino acids decreased during rewarming in infants undergoing cardiac surgery and that 11 continued to decline through 24 hours after ICU admission ^11^. Likewise, Davidson et al. observed postoperative changes in several amino acids, including aspartate, alanine, proline, and glutamate, in infants younger than 120 days ^7^. Our cohort extends these observations across a wider pediatric age range and includes children undergoing surgery without CPB. The smaller metabolic shifts in this group support an association with CPB exposure, although differences in age and procedure type make it difficult to distinguish the contributions of CPB, transfusion, and surgical complexity.

### Developmental variation in the metabolic response to CPB

Restricting the developmental comparison to RBC-primed CPB procedures allowed us to examine age-related differences within a comparable surgical group. Davidson et al. observed that neonates and older infants differed preoperatively, but showed broadly similar shifts after CPB ^7^. Our study revealed some differences between neonates and infants when POD0 and POD1 metabolite abundance was compared to each patient’s baseline PRE value. Several acylcarnitines increased more in neonates, whereas the glycolytic intermediates hexose phosphate, phosphoglycerate, and phosphoenolpyruvate increased in infants. Thus, even when the overall perioperative profiles followed a similar course, the substrates accounting for those changes differed noticeably with age.

Age was also associated with the abundance of individual metabolites at the time of postoperative sampling. This distinction was particularly apparent for acylcarnitines. Several increased more from PRE levels in neonates, even though older age was associated with overall higher POD0 levels of several short- and medium-chain species. Within the arginine pathway, older age was associated with higher POD0 citrulline and lower ornithine and creatinine. These findings illustrate the value of paired preoperative sampling when interpreting an early postoperative measurement in a rapidly developing population. Importantly, diagnosis, surgical complexity, CPB duration, and transfusion exposure also vary with age and may contribute to these differences.

### Perioperative changes in arginine and polyamine metabolism

Among the amino acids that declined after CPB, arginine was notable for its persistent decrease through POD1 in both neonates and infants. Ornithine followed a similar trajectory, consistent with previous reports of arginine depletion and widespread amino acid declines after pediatric CPB (Navaei et al., 2020;Olsen et al., 2025). Conversely, citrulline increased transiently at POD0 before returning toward PRE levels. This differs from the postoperative citrulline depletion reported in other cohorts ^12,16,34^. In our cohort, POD0 citrulline did not differ significantly between the RBC-prime and no-CPB groups after accounting for the PRE level. Sampling time, patient age, and perioperative management may therefore be important when comparing citrulline trajectories across studies.

The decline in arginine and concurrent rise in citrulline increased the citrulline-to-arginine ratio at POD0. This pattern could reflect increased conversion of arginine to nitric oxide (NO) and/or reduced recycling of citrulline to arginine. Although distinguishing between these mechanisms would require measurements of NO metabolites, enzyme activity, or pathway flux. The previously reported association between low postoperative citrulline levels and pulmonary hypertension after congenital heart surgery provides a rationale for perioperative supplementation, as a means to maintain the availability of citrulline, arginine, and NO metabolites ^34^. Indeed, a pilot randomized trial of oral citrulline suggested a lower incidence of postoperative pulmonary hypertension, although the trial was underpowered to establish efficacy ^35^. A subsequent study established a safe, well-tolerated intravenous dosing regimen for infants and young children undergoing cardiac surgery ^36^. To date, the therapeutic benefit of perioperative citrulline supplementation in pediatric cardiovascular disease remains under investigation ^37^.

Within the polyamine branch of arginine metabolism, spermine showed the largest mean decrease in the metabolite panel. Among neonates and infants undergoing RBC-primed CPB, plasma spermine fell below the detection limit at POD0 in 20 of 78 cases (26%), contributing to the large mean decline. By POD1, spermine was detectable again in nearly all affected cases. Each additional 30 minutes of CPB was associated with 42% higher odds of undetectable POD0 spermine, after adjustment for age and PRE levels. Cross-clamp time showed a similar association when modeled separately. Notably, spermine participates in cellular stress responses and redox regulation, and experimental studies have documented changes in myocardial polyamines during ischemia and reperfusion (Pegg, 2016; Stewart et al., 2018; Zhao et al., 2007).

### Early postoperative metabolites and clinical recovery

Among 90 RBC-primed operations, 28 (31%) met at least one criterion for the composite adverse outcome. After adjustment for age, weight, and CPB duration, POD0 levels of 16 metabolites were associated with the composite adverse outcome. Similar associations between perioperative metabolite levels and postoperative morbidity and mortality have been reported in pediatric cardiac surgery cohorts, although the specific metabolites and clinical endpoints varied across studies ^7,13–15^. In the infant cohort studied by Olsen et al., lower glutamine and higher phenylalanine were associated with a composite of cardiac arrest, death, mechanical circulatory support, or ICU length of stay above the 75th percentile ^11^. Davidson et al. identified alterations in aspartate and nicotinamide metabolism associated with mortality, while Cooney et al. found that elevated tyrosine, alanine, proline, and methionine contributed to adverse postoperative outcomes, including low cardiac output syndrome ^7^ ^13^.

In our cohort, higher POD0 levels of leucine and four short-chain acylcarnitines were consistently associated with higher odds of the composite adverse outcome. A 1-SD higher POD0 leucine level was associated with 2.37-fold higher odds, with similar estimates for AcCa 5:0, AcCa 4-DC, AcCa 3:0, and AcCa 5:1 (ORs, 2.36–2.59). However, the direction of the leucine association differs from that reported by Heibel et al., who found that higher leucine was associated with more favorable cardiac outcomes in neonates ^14^. Differences in patient age, sampling time, and the use of a cardiac-specific versus a broader composite outcome may help explain this discrepancy. The accompanying acylcarnitine findings give the leucine association biological context. Branched-chain amino acid catabolism generates several short-chain acyl intermediates ^39^, and circulating acylcarnitines have been linked to variation in mitochondrial substrate utilization and cardiovascular outcomes ^40–42^. Higher circulating levels of short-chain acylcarnitines have also been associated with prolonged ICU stays in critically ill adults ^43^ and trauma patients ^6^. In our cohort, pantothenate exhibited the strongest association with increased odds of the composite adverse outcome (OR=4.67 per SD), further implicating coenzyme A and acyl-group metabolism ^44^. Together, these findings warrant further investigation into whether differences in substrate availability, mitochondrial oxidation, or clearance contribute to the elevated postoperative levels of leucine and short-chain acylcarnitines associated with adverse outcomes, in like fashion to alterations of this pathway in inborn errors of metabolism such as maple syrup urinary disease ^39^.

Several arginine-related metabolites were also associated with postoperative outcomes, further supporting the potential relevance of arginine–NO–polyamine metabolism to surgical recovery. Higher POD0 creatinine and N-acetylornithine levels were associated with lower odds of the composite adverse outcome. In unadjusted analyses, higher citrulline was similarly associated with lower odds, whereas higher spermidine was associated with higher odds. Both creatinine and citrulline levels varied with age in our cohort, underscoring the importance of accounting for developmental differences, and consistent with reported age-related effects on this pathway in adults across lifespan ^22^. Heibel et al. identified arginine biosynthesis among the pathways associated with neonatal morbidity and mortality, with ornithine contributing to their outcome models ^14^. Similarly, in single-ventricle infants undergoing stage 2 palliation, lower postoperative arginine, citrulline, ornithine, and glutathione levels were associated with longer hospitalization, while higher asymmetric dimethylarginine at 24 hours was associated with a greater hypoxemia burden ^12^. In our cohort, higher levels of several metabolites related to glutathione metabolism, including SAH, homocysteine, and γ-glutamylglutamine, were associated with lower odds of the composite outcome. SAH and homocysteine link methionine-cycle metabolism to the transsulfuration pathway, which supplies substrates for oxidant stress -induced isoaspartyl-damage repair ^45^ and glutathione synthesis, while γ-glutamylglutamine participates in glutathione turnover and amino acid transport ^46^. Glutathione-related pathways were among those most affected following pediatric CPB ^7^, and lower postoperative glutamine levels have also been associated with adverse outcomes ^11^. Concurrent measurements of glutathione redox status and these circulating metabolites may help determine whether differences in antioxidant capacity contribute to variability in postoperative recovery.

Finally, higher POD0 levels of glucose, ribose, and dodecanedioic acid were associated with lower odds of the composite adverse outcome. Glucose and ribose participate in carbohydrate metabolism and nucleotide synthesis, while dodecanedioic acid is generated through fatty acid ω-oxidation ^47–49^. These metabolic pathways are significantly impacted by CPB, and disturbances in glucose homeostasis have been linked to surgical stress and adverse postoperative outcomes in children (Agus et al., 2012; Davidson et al., 2018; Preissig et al., 2009). However, interpretation of postoperative glucose and mannitol levels warrants caution, as glucose may be introduced through RBCs and mannitol is routinely added to the CPB prime. Incorporating the composition and volume of administered products into future analyses would help distinguish the contributions of perioperative exposures and endogenous metabolism to postoperative metabolite profiles. Together, these findings suggest that energy-related metabolism plays a role in postoperative recovery.

Collectively, the associations between early postoperative metabolite levels and clinical outcomes implicate pathways involved in mitochondrial substrate utilization, arginine metabolism, and redox regulation. Whether differences in these metabolic responses directly impact recovery following pediatric cardiac surgery warrants further investigation.

## LIMITATIONS

This single-center cohort was clinically heterogeneous, and the small no-CPB group (n=11) differed from the CPB groups in age and procedure type, limiting our ability to isolate the effects of CPB. Differences in group size also influenced statistical power, and repeated operations in a few individual patients could introduce within-patient correlation. Age-group comparisons were unadjusted and can reflect differences in surgical complexity, CPB duration, and transfusion exposure in addition to developmental maturation. Exact RBC storage duration times were not documented, and perioperative feeding was not documented despite its potential influence on circulating amino acids. Sampling was limited to the early postoperative period, with POD0 samples collected approximately 3 hours after CPB separation and follow-up ended at POD1, while metabolic profiles were still evolving. Notably, relative plasma metabolite levels cannot establish tissue origin, enzyme activity, or metabolic flux and may also reflect perioperative exposures. Finally, outcome analyses were exploratory and did not account for diagnosis or surgical complexity. The composite outcome included events of differing clinical severity and a cohort-specific threshold for prolonged hospitalization. Larger studies are needed to validate these associations and examine individual postoperative outcomes.

## CONCLUSIONS

Pediatric cardiac surgery with CPB was associated with broad perioperative metabolic remodeling that remained evident through POD1 and was less pronounced following surgery without CPB. Neonates and infants shared a similar overall response, although the magnitude of change differed for several glycolytic intermediates and acylcarnitines. Arginine depletion persisted through POD1, while a transient loss of detectable spermine was associated with longer CPB duration. Importantly, early postoperative levels of metabolites involved in branched-chain amino acid, arginine, and glutathione metabolism were associated with adverse postoperative outcomes after adjustment for age, weight, and CPB duration. Future multicenter studies should integrate longitudinal metabolomic profiling with nutritional and transfusion exposures, surgical complexity, and clinical outcomes to determine whether changes from an individual patient’s preoperative baseline improve postoperative risk stratification and identify potentially modifiable pathways contributing to recovery.

## Data Availability

All data produced in the present work are contained in the manuscript.

## Acknowledgements

The authors acknowledge the Pathology & Laboratory Medicine Research Core at Children’s National Hospital for assistance with biospecimen retrieval including Meghan Delaney DO, William Suslovic, Casey Yarbrough, and Nhu Chau. The authors acknowledge Drs. Ian S. Lacroix and Daniel Stephenson and the CU Anschutz School of Medicine Metabolomics Core for technical support with metabolomics sample processing. They also acknowledge staff at the Heart Research Institute of Children’s National Hospital for help with consent, including Desiree Nwanze and Alix Fetch.

## Supplemental Material

**Supplemental Tables.**

**Supplemental Table 1** Biomarker Annotation

**Supplemental Table 2** PQN/Log2 normalized data per surgery

**Supplemental Table 3** Change in metabolite abundance from PRE to POD0 by surgical group

**Supplemental Table 4** Metabolite Δlog₂ and age correlations in neonates and infants

**Supplemental Table 5** Composite Outcome Analysis

**Supplemental Figure 1.**
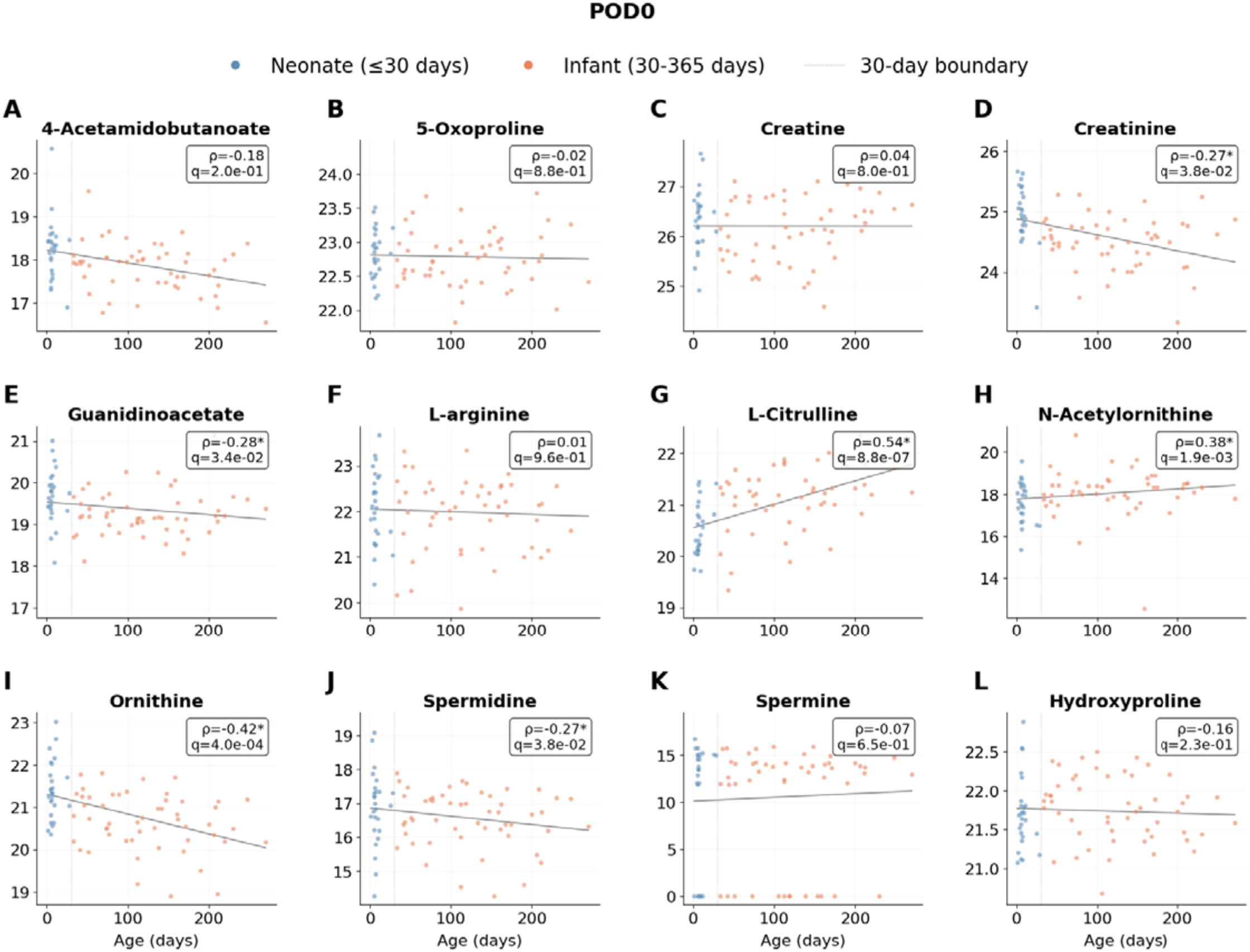
Continuous age versus individual arginine–nitric oxide-related pathway metabolites at POD0. Continuous age analysis shows significant age-dependent variation in several arginine–NO-related pathway metabolites at POD0 (dotted line showing the 30-day neonatal cutoff). The graphs denote the Spearman correlation coefficient (ρ) and FDR-adjusted q-value for each metabolite. Of the twenty-four correlations tested (twelve metabolites × two timepoints, single Benjamini–Hochberg correction), nine remained significant after FDR correction. At POD0, six metabolites showed significant associations with age: citrulline (ρ = 0.54, q = 8.8×10^⁻^□) and N-acetylornithine (ρ = 0.38, q = 1.9×10^⁻^³) showed positive associations, whereas ornithine (ρ = −0.42, q = 4.0×10^⁻^□), guanidinoacetate (ρ = −0.28, q = 0.034), creatinine (ρ = −0.27, q = 0.038), and spermidine (ρ = −0.27, q = 0.038) showed negative associations. Approximately one-quarter of patients had no detectable spermine at POD0, limiting interpretation of its correlation with age. This phenotype is analyzed separately in the main text.

**Supplemental Figure 2.**
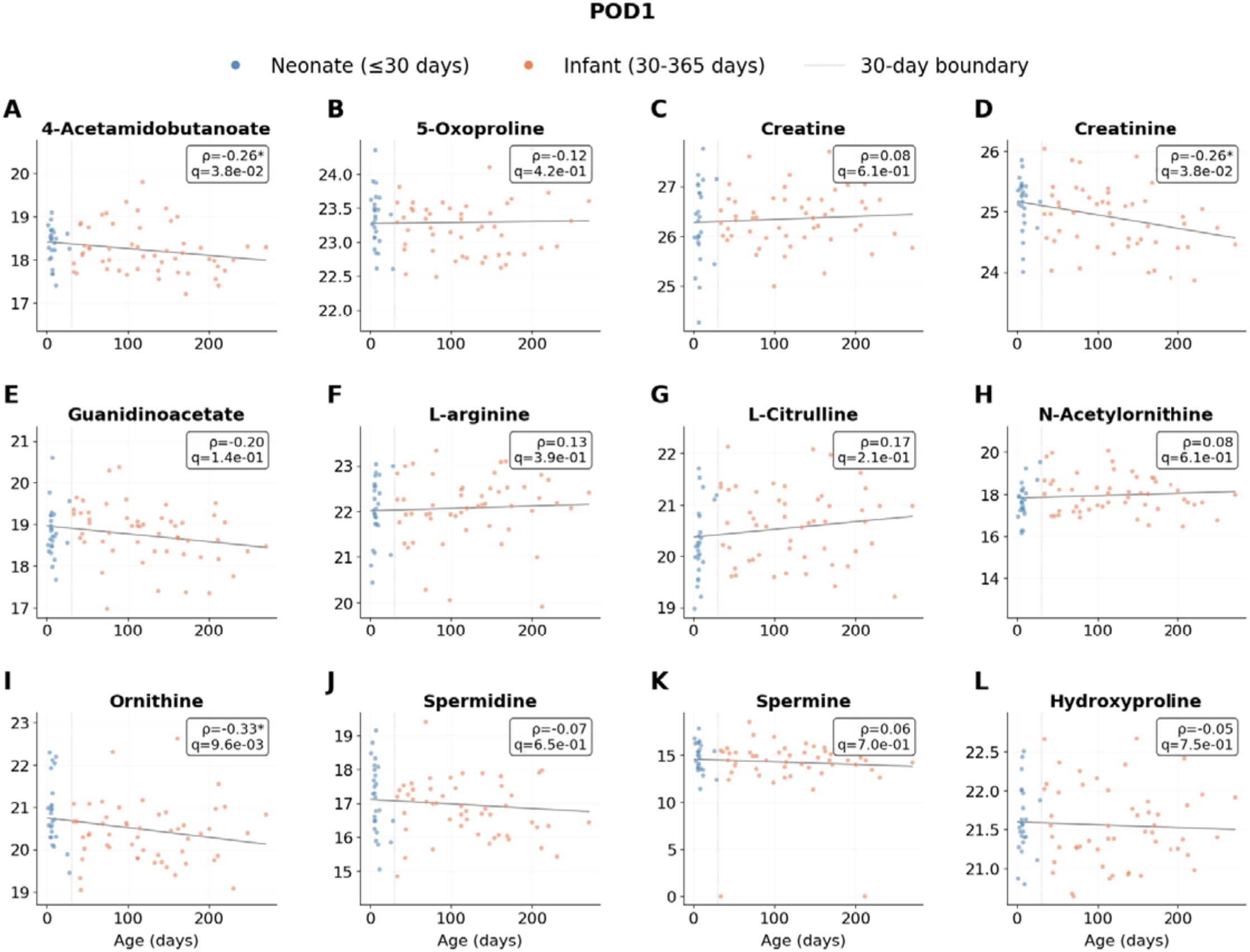
Continuous age versus individual arginine–nitric oxide-related pathway metabolites at POD1. Continuous age analysis at POD1 identified three significant negative associations: ornithine (ρ = −0.33, q = 9.6×10⁻³), creatinine (ρ = −0.26, q = 0.038), and 4-acetamidobutanoate (ρ = −0.26, q = 0.038). The graphs denote the Spearman correlation coefficient (ρ) and FDR-adjusted q-value for each metabolite, with the dotted line indicating the 30-day neonatal cutoff. Associations for ornithine and creatinine remained significant at POD1, whereas those for citrulline, N-acetylornithine, guanidinoacetate, and spermidine were no longer significant. Arginine, creatine, spermine, 5-oxoproline, and trans-4-hydroxy-L-proline showed no significant association at either timepoint. Overall, age-related associations within this pathway appeared more pronounced during the acute postoperative period at POD0 and partially attenuated by POD1. Only two patients remained below the limit of detection for spermine at POD1.

